# Hypoxia Burden and Clinical Outcomes in the Preterm Infant

**DOI:** 10.64898/2026.12.26.26371531

**Authors:** Robert J. Halliday, Murray K. Hinder, Sabrina Schaly, Alistair L. McEwan, Mark B. Tracy

## Abstract

**Background:** Intermittent hypoxia (IH) in preterm infants is linked to adverse long-term neurological outcomes, but its association with short-term morbidities, namely intraventricular haemorrhage (IVH), necrotising enterocolitis (NEC), retinopathy of prematurity (ROP) and chronic lung disease (CLD), is unclear. This study adds an integrated measure of desaturation depth and duration and relates it to early outcomes.

**Methods:** Infants <34 weeks’ gestation managed in a single NICU (2014–2023) were included. An algorithm detected SpO_2_ <80% for more than 10 seconds from 1 Hz pulse oximetry. Episode severity was derived from the area between the 80% threshold and the saturation curve and summed daily as hypoxia burden, then matched with clinical data.

**Results:** Among 1,803 infants, 614,872 IH episodes occurred over 978,307 recording hours. Daily episodes rose with postmenstrual age, peaking at 27-28 weeks. Predicted morbidity risk was generally lowest in the middle exposure deciles and highest in the top decile, with the steepest rise for CLD and severe ROP. When added to gestational age, birthweight, sex and antenatal steroids, neither exposure improved discrimination for IVH, NEC or ROP. Both produced a small improvement for CLD (episode count ΔC 0.007, 95% CI 0.003 to 0.014; burden 0.008, 0.003 to 0.015). Mortality was 2.9%; non-survivors had fewer daily episodes (median 0 vs 2), which was not significant after adjustment.

**Conclusions:** In this large cohort, the predicted risk of CLD and severe ROP was greatest in infants with the highest IH exposure. Beyond baseline risk factors, however, IH added little predictive information, with only a small improvement for CLD. Hypoxia burden offered no clear advantage over episode count.

## Introduction

Perinatal hypoxia [1], particularly with ischaemia, is well established as a major cause of death and disability, whereas the role of less severe intermittent hypoxia (IH), which is ubiquitous in the maturing preterm infant, is less clear.

Hypoxia is implicated, as a correlate or cause, in several important neonatal morbidities and in neurodevelopmental impairment [2, 3]. Given the pivotal role of oxygenation in determining both short- and long-term outcomes, there has been considerable effort to determine the optimum oxygen saturation target in preterm infants. There is a concept of balance where insufficient oxygen may affect neurodevelopment and excessive oxygen may contribute to retinopathy and inflammation-mediated tissue damage in the lungs and gut [3].

IH brought about by immature lung function and regulation of respiration has also been implicated as a multifactorial mechanism associated with adverse outcomes [4, 5]. While there is accumulating evidence of this association and some suggestion of causality from animal models [6], this has not been replicated in human trials. If IH is causal, then modification by careful oxygen targeting and caffeine should provide a measurable benefit. While there are demonstrated benefits in several important outcomes following caffeine therapy, the precise mechanisms have not been firmly established [7, 8].

Despite the conduct and meta-analysis [9] of international multi-centre clinical trials, the optimum oxygen saturation target for preterm infants remains elusive [10, 11]. Part of the difficulty is the intermittent nature of hypoxia, where numerous episodes of varying duration and severity occur, making it hard to maintain oxygen saturation within the desired target range. This was noted in the BOOST-II trial, where there was considerable overlap in exposure between the low-target group, which spent approximately 20% of the time within the target range, and the high-target group, which spent around 32% [12].

These factors have led to interest in assessing IH and its association with important short-term outcomes such as intraventricular haemorrhage (IVH), necrotising enterocolitis (NEC) and retinopathy of prematurity (ROP). An increase in IH has been associated with low oxygen saturation targets [13], retinopathy requiring laser [14], an increase in inflammatory markers [15] and the development of chronic lung disease (CLD) [16, 17]. So far, links to other outcomes such as IVH, NEC, and milder forms of ROP have been inconsistent. This may, at least in part, be due to the relatively low prevalence of these outcomes.

Much of the published IH research uses varying definitions of episode thresholds for both oxygen saturation and duration. Many clinical trials (e.g., SUPPORT [10], BOOST-II [11], COT [18]) used oxygen saturation (SpO_2_) target ranges of 85–95%, with low-saturation alarm limits of around 80%, although this differs from usual alarm settings (<90%) and the American Academy of Pediatrics target range (90–95%) [19]. Recent studies have adopted a fall in oxygen saturation to <80% with a minimum duration of 10 seconds [16, 20].

In addition to frequency, each episode can be further characterised by duration, depth of desaturation and a cumulative measure of hypoxia burden calculated as the area between the hypoxia threshold and the saturation curve. Hypoxia burden has been associated with the development of CLD in a study of 129 infants born at less than 29 weeks gestation [17], however, replication in a larger cohort is warranted.

This study aimed to quantify intermittent hypoxia in a large cohort of preterm infants using both episode frequency and an integrated measure of hypoxia burden (the area between the 80% threshold and the saturation curve), and to determine whether either measure is associated with short-term outcomes (IVH, ROP, NEC and CLD) and improves prediction beyond established risk factors.

## Methods

The dataset was constructed from a cohort of preterm infants cared for in the Neonatal Intensive Care Unit (NICU) located at Westmead Hospital, Sydney, Australia, between 3 January 2014 and 31 December 2023. Infants who were born at <34 weeks’ gestational age (GA) and had matching physiological data, from birth until 36 weeks’ postmenstrual age (PMA), were included. This dataset provides matched clinical and physiological data, which include detected hypoxic episode characteristics. Oxygen saturation was obtained from bedside monitors (IntelliVue MX800, Philips Medical Systems, Böblingen, Germany) at 1 Hz using Masimo sensors (Masimo Corporation, Irvine, CA, USA) with the signal averaged over 8 seconds.

Episode characteristics were calculated using a custom algorithm that processed the physiological data stream, detecting and classifying episodes of hypoxia. IH was defined as a reduction in oxygen saturation to less than 80% with a duration of more than 10 seconds.

Episodes longer than 5 minutes were excluded as not being intermittent. The algorithm was checked by the lead author through visual inspection of 100 randomly selected detected episodes each of hypoxia and hyperoxia. The details of the algorithm, including validation, have previously been described [21]. Quantification of episode frequency and hypoxia burden is described under Statistical analysis.

Clinical data items included GA, birthweight (BW), sex and antenatal steroids. Date of birth was used with GA to calculate PMA. Ventilation was defined as invasive ventilation, provided via an endotracheal tube, as either conventional mechanical ventilation or high-frequency oscillation, and excluded non-invasive support.

### Outcome variables

The short-term clinical outcomes used for comparison had the following definitions and coding:

Mortality: Death from any cause during the initial hospital admission before discharge home as recorded in the clinical dataset.

Necrotising enterocolitis (NEC):

- None
- Clinical: received treatment for NEC (includes suspending feeds, blood cultures and treatment with antibiotics).
- Proven: confirmed radiologically or at operation.

Retinopathy of prematurity (ROP): The worst stage in either eye during the initial hospital admission.

- None seen: no changes seen
- Stage I: demarcation line present
- Stage II: ridge present
- Stage III: ridge with extra-retinal fibrovascular proliferation
- Stage IV: partial retinal detachment
- Stage V: total retinal detachment

Intraventricular haemorrhage (IVH): The worst grade seen on either the right or left side [22].

- None
- Grade 1: subependymal germinal matrix haemorrhage
- Grade 2: intraventricular haemorrhage with no ventricular dilatation
- Grade 3: intraventricular haemorrhage with the ventricle distended with blood
- Grade 4: intraparenchymal haemorrhage

The definition of chronic lung disease changed over the course of the study. At commencement, chronic lung disease was defined as a need for supplemental oxygen at 36 weeks’ postmenstrual age. From 2016, for infants born at less than 28 weeks’ gestation, this was supplemented by physiological testing with a protocol derived from the Shift Test [23] and Oxygen Reduction Test [24].

NEC, ROP and IVH were cast into dichotomous variables arranged by severity, with NEC combining clinical and proven categories, ROP combining stages III to V versus the other categories, and IVH combining grades 3 and 4 versus lesser grades. These binary variables were used as the outcome variables when developing logistic regression models.

## Statistical analysis

Mortality was analysed as a binary outcome using logistic regression with the same covariates as the other outcomes (gestational age, birthweight, sex and antenatal steroids), with median daily episodes and median daily hypoxia burden entered untransformed in separate models.

For each infant-day, the number of IH episodes was counted. Each episode was also characterised by its desaturation area, calculated as the sum of the differences between SpO_2_ and the 80% threshold over the episode duration (saturation-seconds, %s). Daily hypoxia burden was defined as the sum of episode areas for each infant-day. Per-infant exposures were then summarised as the median daily episodes and the median daily hypoxia burden across all days.

Confidence intervals for medians were calculated using a bootstrap method due to the skewed distribution. The data were divided into deciles according to each infant’s median daily episodes and median daily hypoxia burden. Because median daily hypoxia episodes are a discrete count, tied infants were assigned across adjacent deciles according to their position in the dataset, resulting in identical exposure values in adjacent deciles.

To describe how outcome risk varied across these deciles, a logistic regression model was fitted to all infants for each outcome, including gestational age, birthweight, sex, antenatal steroids and the square root of the exposure (median daily episodes or median daily hypoxia burden) as a continuous term. The square-root form was used for the decile-based predicted probabilities to accommodate the skewed exposure distribution; untransformed exposure was used for discrimination and odds ratios so that effects are interpretable per episode per day. Each infant’s predicted probability was calculated from the fitted model using their own observed covariate and exposure values, and these were averaged within exposure deciles to give the mean predicted probability. Ninety-five percent confidence intervals are percentile intervals from 1,000 non-parametric bootstrap resamples of infants, with the model refitted in each resample.

The longitudinal variation in daily hypoxia episodes was analysed separately, using negative binomial mixed-effects models fitted to infant-day counts. Time was represented by PMA (weeks) with linear and quadratic terms to capture the rise and subsequent decline in episode frequency. CLD status was included as a fixed effect, together with its interaction with the linear and quadratic PMA terms, to test whether the trajectory differed between infants who did and did not develop CLD. A random intercept for each infant accounted for within-infant correlation across repeated daily measurements.

The ability of median daily episodes to identify infants who developed CLD was assessed using receiver operating characteristic (ROC) analysis. The area under the curve (AUC) was calculated, and the optimal threshold was defined as the value maximising the Youden index (sensitivity + specificity − 1).

Incremental discrimination was assessed by adding each exposure (per-infant median daily episodes or median daily hypoxia burden, entered untransformed) to a baseline logistic regression model including gestational age, birthweight, sex and antenatal steroids. C-statistics were corrected for optimism using Harrell’s bootstrap method (200 resamples) [25]. ΔC was defined as the corrected C-statistic of the extended model minus that of the baseline model.

The 95% confidence intervals were percentile intervals from a nested bootstrap, in which the optimism correction (200 resamples) was repeated within each of 1,000 outer resamples.

To assess whether the association between hypoxia exposure and CLD was explained by respiratory illness severity, a sensitivity analysis added invasive ventilation to the baseline model. Invasive ventilation was defined as described above and entered as the square root of days ventilated, to reduce skew. Median daily episodes and median daily hypoxia burden were entered untransformed, so odds ratios are expressed per additional episode per day or per additional 1,000 %s per day (the exponentiated regression coefficient, with 95% confidence intervals from the fitted model). We compared ΔC (optimism-corrected, with bootstrap 95% CIs as above) and these odds ratios with those from the model without ventilation.

All statistical calculations were undertaken using R version 4.5.2 (2025) [26] with glmmTMB [27] used for mixed models.

### Ethics

The study was conducted with the approval of the Sydney Children’s Hospitals Network Human Research Ethics Committee (2021/ETH00824). Consent was waived as the dataset was de-identified.

## Results

A total of 1,803 infants who were born at less than 34 weeks’ gestation and had matching physiological data were admitted between 3 January 2014 and 31 December 2023. There were 978,307 hours recorded with a mean recording time per infant of 542.6 hours (95% CI 515 to 570). From this, 614,872 episodes of IH were identified. The missing data rate was 0.13% of all recorded values.

Mortality was 2.9%; half of the deaths occurred before 28 weeks’ gestation (Figure 1) and half within the first 2 weeks of life. Infants who died had a lower median daily episode count (0; Q1 0.0, Q3 8.9) than survivors (2; Q1 0.0, Q3 5.0). After adjustment for gestational age, birthweight, sex and antenatal steroids, median daily episode count was not significantly associated with mortality (adjusted OR 0.98 per additional episode per day, 95% CI 0.95 to 1.00; p = 0.07). Median daily hypoxia burden was likewise not significantly associated with mortality (adjusted OR 0.99 per additional 1,000 %s per day, 95% CI 0.95 to 1.01; p = 0.42).

**Figure 1.**
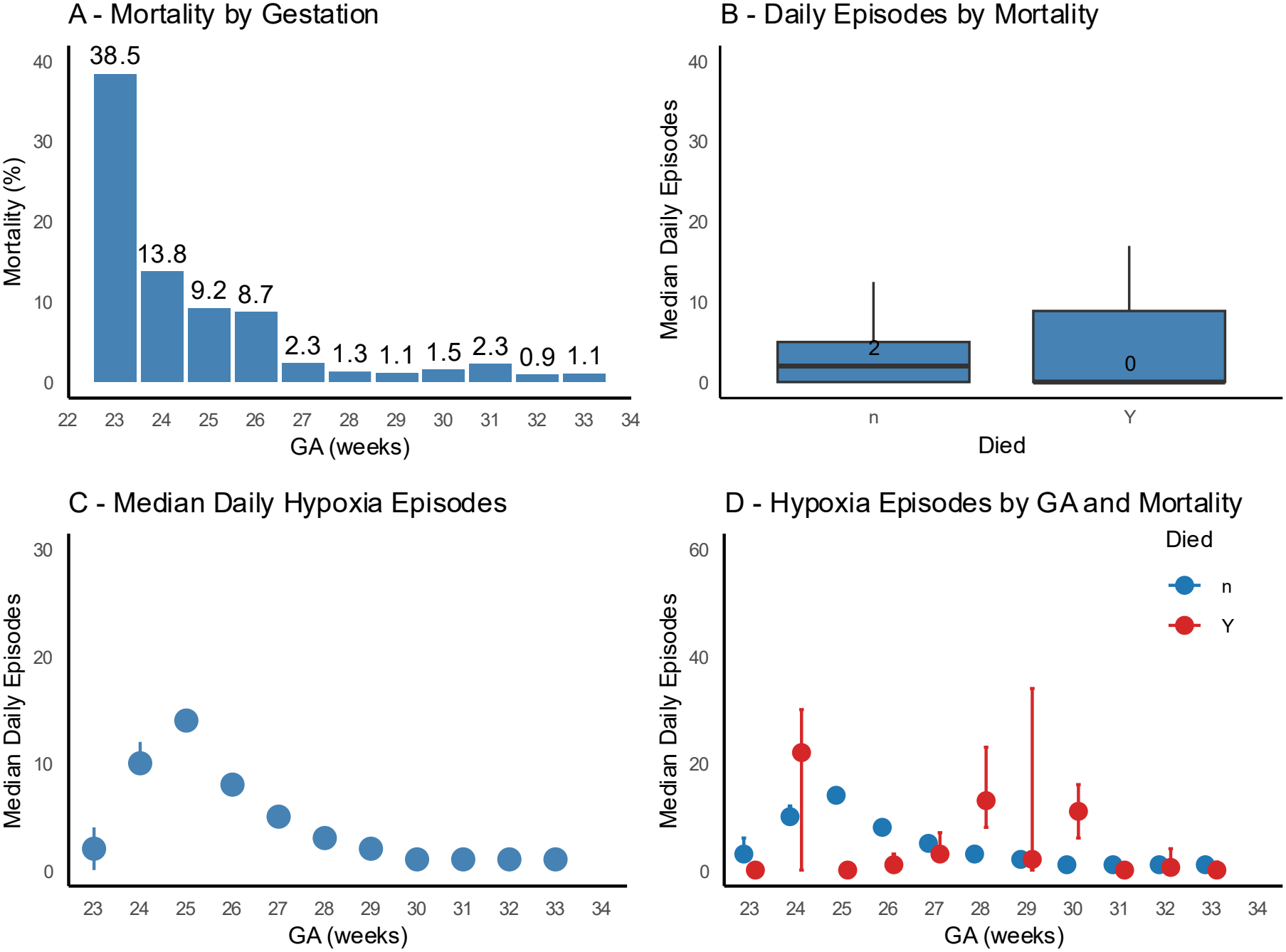
Mortality and hypoxia episodes. (A) Mortality (%) by gestational age (GA) at birth. (B) Median daily hypoxia episodes in survivors (n) and infants who died (Y); numbers in the boxes are group medians. (C) Median daily hypoxia episodes by GA for the whole cohort. (D) Median daily hypoxia episodes by GA in survivors (n, blue) and infants who died (Y, red). In B, boxes show the median and interquartile range (IQR), and whiskers extend to the most extreme value within 1.5 × IQR; outliers are not shown. In C and D, points are medians and error bars are bootstrap 95% confidence intervals.

Short-term clinical outcomes were assessed against both median daily episodes and median daily burden (Figure 2, Figure 3).

**Figure 2.**
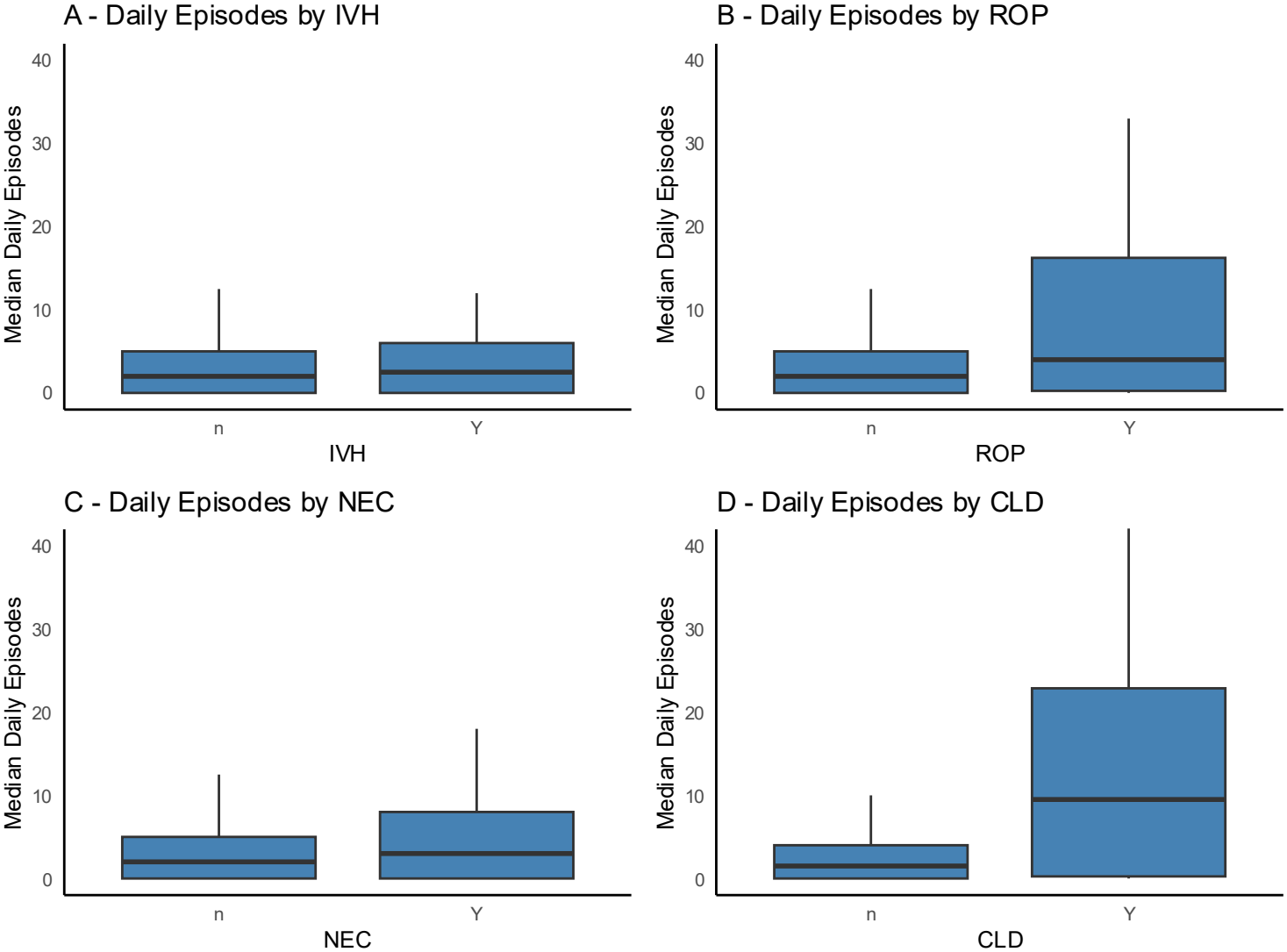
Median daily hypoxia episodes by short-term outcome. Infants without (n) and with (Y) (A) intraventricular haemorrhage (IVH) grade 3 or 4, (B) retinopathy of prematurity (ROP) stage III to V, (C) clinical or proven necrotising enterocolitis (NEC) and (D) chronic lung disease (CLD). Boxes show the median and IQR, and whiskers extend to the most extreme value within 1.5 × IQR; outliers are not shown. The y-axis is truncated just above 40 episodes per day.

**Figure 3.**
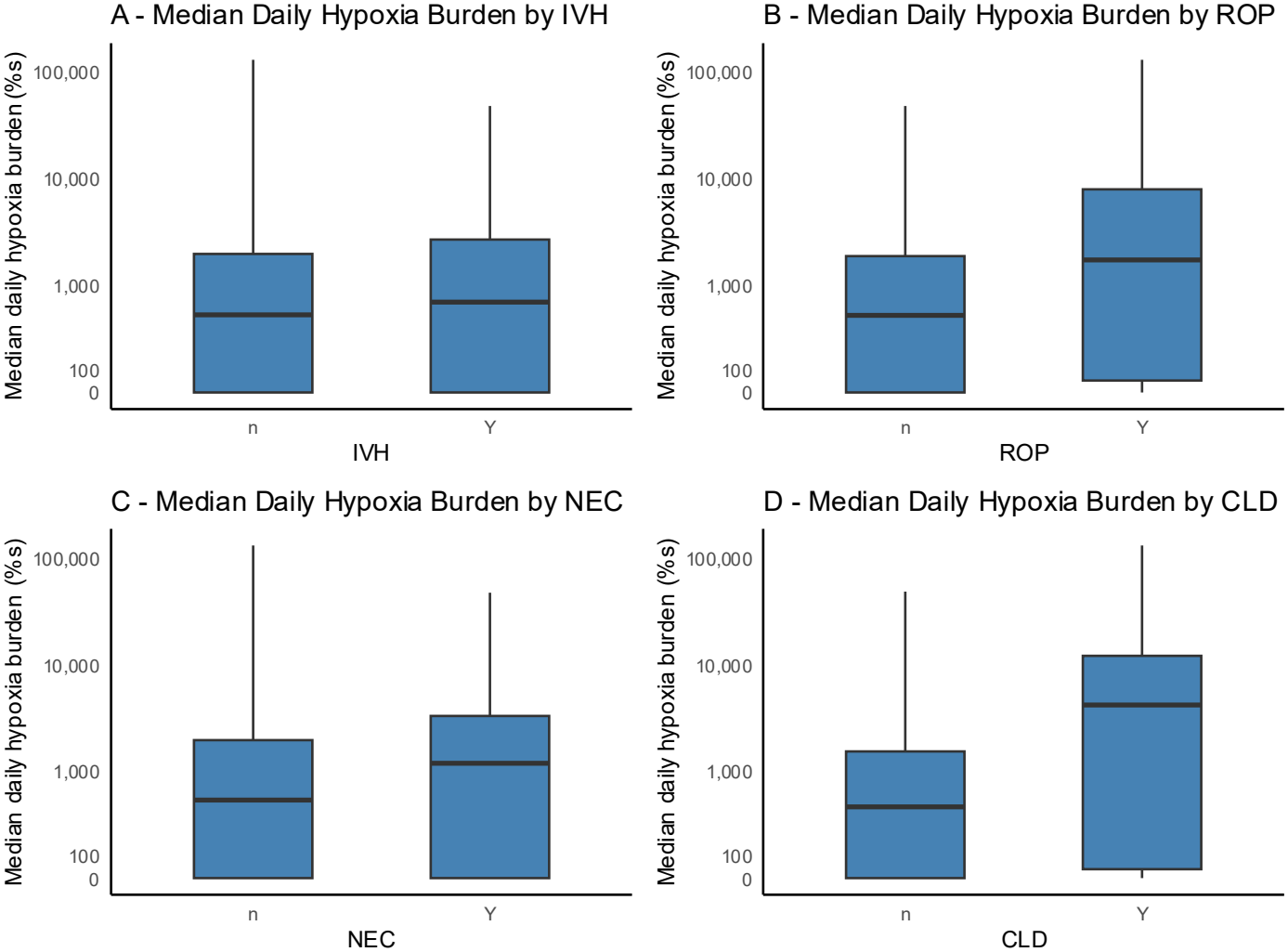
Median daily hypoxia burden by short-term outcome. Panels, outcome definitions and box plot conventions are as in Figure 2. Hypoxia burden is the daily sum of the area between the 80% SpO_2_ threshold and the saturation curve, in saturation-seconds (%s). The y-axis uses a pseudo-logarithmic scale to accommodate zero values, and whisker limits were calculated on the transformed scale.

Table 1**Error! Reference source not found.** shows the relationship between median daily hypoxia episodes and the probability, as predicted by regression models, of developing adverse outcomes for each decile according to episode count. Table 2 shows the relationship for median daily hypoxia burden. Higher deciles were associated with progressively higher probabilities of CLD, ROP and NEC, with the steepest increases above the seventh decile.

**Table 1.** Association of median daily hypoxia episodes with short-term outcomes Predicted probability (%) (95% CI).

| **Decile** | **Daily Episodes** | **IVH** | **ROP** | **NEC** | **CLD** |
|---|---|---|---|---|---|
| 1 | 0.0 (0.0, 0.0) | 3.20 (1.72, 5.35) | 4.12 (2.38, 6.36) | 3.43 (2.30, 4.77) | 6.99 (4.79, 9.55) |
| 2 | 0.0 (0.0, 0.0) | 3.18 (1.73, 5.21) | 4.19 (2.47, 6.21) | 4.17 (2.64, 6.10) | 8.13 (5.65, 11.03) |
| 3 | 0.0 (0.0, 0.0) | 3.28 (1.78, 4.98) | 4.58 (2.67, 6.74) | 3.75 (2.38, 5.46) | 7.58 (5.22, 10.26) |
| 4 | 1.0 (1.0, 1.0) | 1.24 (0.63, 1.93) | 1.22 (0.57, 2.13) | 2.15 (1.45, 2.89) | 4.89 (3.62, 6.56) |
| 5 | 1.0 (1.0, 1.5) | 1.44 (0.77, 2.21) | 1.76 (0.94, 2.90) | 2.39 (1.57, 3.21) | 5.90 (4.21, 7.65) |
| 6 | 2.0 (2.0, 2.0) | 1.74 (0.99, 2.75) | 2.76 (1.63, 4.23) | 2.70 (1.86, 3.63) | 7.85 (5.77, 10.04) |
| 7 | 3.0 (3.0, 3.0) | 1.76 (1.00, 2.64) | 2.34 (1.49, 3.45) | 2.66 (1.84, 3.54) | 8.54 (6.67, 10.59) |
| 8 | 5.0 (5.0, 5.0) | 2.34 (1.24, 3.44) | 4.14 (2.71, 5.78) | 3.06 (2.13, 4.05) | 11.85 (9.34, 14.40) |
| 9 | 9.0 (9.0, 10.0) | 2.90 (1.78, 4.28) | 6.61 (4.68, 8.66) | 4.49 (3.11, 6.10) | 21.66 (18.05, 24.97) |
| 10 | 23.0 (21.2, 25.0) | 3.87 (2.08, 6.19) | 14.32 (9.98, 19.15) | 6.14 (3.53, 9.52) | 48.72 (42.16, 55.32) |

**Table 2.** Association of median daily hypoxia burden with short-term outcomes Predicted probability (%) (95% CI).

| **Decile** | **Daily Burden (%s** | **IVH** | **ROP** | **NEC** | **CLD** |
|---|---|---|---|---|---|
| 1 | 0.0 (0.0, 0.0) | 2.97 (1.58, 5.09) | 4.03 (2.32, 6.22) | 3.35 (2.28, 4.69) | 7.04 (4.91, 9.44) |
| 2 | 0.0 (0.0, 0.0) | 2.94 (1.59, 4.94) | 4.08 (2.53, 6.00) | 4.08 (2.63, 5.95) | 8.20 (5.80, 10.93) |
| 3 | 0.0 (0.0, 0.0) | 3.21 (1.80, 4.96) | 4.48 (2.65, 6.63) | 3.74 (2.45, 5.40) | 7.61 (5.26, 10.24) |
| 4 | 202.8 (189.2, 216.0) | 1.41 (0.76, 2.28) | 1.77 (0.90, 3.09) | 2.52 (1.64, 3.46) | 5.59 (3.95, 7.25) |
| 5 | 388.5 (367.5, 402.8) | 1.25 (0.70, 1.88) | 1.61 (0.83, 2.80) | 2.35 (1.59, 3.18) | 5.68 (4.15, 7.45) |
| 6 | 685.2 (657.5, 716.0) | 2.23 (1.27, 3.44) | 2.86 (1.74, 4.39) | 3.03 (2.13, 3.98) | 8.44 (6.41, 10.55) |
| 7 | 1157.8 (1113.5, 1199.0) | 1.55 (0.89, 2.24) | 2.33 (1.45, 3.23) | 2.53 (1.79, 3.32) | 7.95 (6.16, 9.80) |
| 8 | 1995.0 (1957.2, 2074.8) | 2.06 (1.20, 3.11) | 4.15 (2.63, 5.92) | 3.17 (2.21, 4.16) | 11.49 (8.85, 14.05) |
| 9 | 4305.2 (4004.0, 4520.0) | 3.42 (2.08, 4.89) | 6.31 (4.49, 8.37) | 4.29 (2.96, 5.81) | 20.92 (17.64, 24.61) |
| 10 | 12678.2 (11288.0, 13778.6) | 3.90 (1.88, 6.45) | 14.42 (9.76, 19.21) | 5.89 (3.24, 9.08) | 49.17 (42.65, 56.16) |

Predicted risk followed a J-shaped pattern across deciles of median daily episodes (Table 1). Deciles 1–3 all had a median of zero, indicating no episodes on at least half of recorded days, and were therefore considered together. Predicted risk in this group (CLD 7.0–8.1%, ROP 4.1– 4.6%, NEC 3.4–4.2%, IVH 3.2–3.3%) was higher than in decile 4 (4.89%, 1.22%, 2.15% and 1.24%, respectively). From decile 4, risk generally increased with exposure, most steeply in deciles 9 and 10, reaching 48.72% for CLD, 14.32% for ROP, 6.14% for NEC and 3.87% for IVH.

Whether either exposure improved discrimination beyond the baseline risk factors (gestational age, birthweight, sex and antenatal steroids) was assessed using optimism-corrected C-statistics. Adding median daily episodes or median daily burden to a baseline model of established risk factors did not improve discrimination for IVH, NEC or ROP (ΔC −0.013 to −0.001; all 95% CIs spanning zero). There was a small improvement for CLD (ΔC 0.007 [95% CI 0.003 to 0.014] for episodes and 0.008 [0.003 to 0.015] for burden; baseline C 0.891; Table 3).

**Table 3.** Incremental discrimination of hypoxia exposures beyond baseline risk factors (n = 1,803).

| **Outcome** | **Events** | **Exposure added** | **Baseline C (corrected)** | **Extended C (corrected)** | **ΔC (corrected)** | **95% CI for ΔC** |
|---|---|---|---|---|---|---|
| IVH | 45 | Median episodes | 0.878 | 0.871 | −0.007 | [−0.017, 0.018] |
|  |  | Median burden | 0.878 | 0.865 | −0.013 | [−0.019, 0.017] |
| NEC | 63 | Median episodes | 0.776 | 0.774 | −0.001 | [−0.007, 0.014] |
|  |  | Median burden | 0.776 | 0.772 | −0.004 | [−0.009, 0.018] |
| ROP | 83 | Median episodes | 0.923 | 0.922 | −0.001 | [−0.002, 0.003] |
|  |  | Median burden | 0.923 | 0.921 | −0.001 | [−0.003, 0.002] |
| CLD | 238 | Median episodes | 0.891 | 0.898 | 0.007 | [0.003, 0.014] |
|  |  | Median burden | 0.891 | 0.898 | 0.008 | [0.003, 0.015] |

C = C-statistic; ΔC = extended minus baseline, calculated from unrounded values. Corrected values are bootstrap optimism-corrected C-statistics (200 resamples); 95% CIs are percentile intervals from a nested bootstrap (1,000 outer resamples). Baseline model: GA, BW, sex, antenatal steroids.

## Chronic lung disease

Daily episodes followed an inverted-U trajectory with PMA peaking at 27-28 weeks (Figure 4) before declining. Infants who developed CLD had higher episode rates (rate ratio 4.6, 95% CI 4.1 to 5.2, at the centre PMA of 28 weeks) and a more sharply peaked trajectory (CLD × quadratic PMA interaction, p < 0.001), whereas the linear trend did not differ between groups (p = 0.37) (Figure 4).

**Figure 4.**
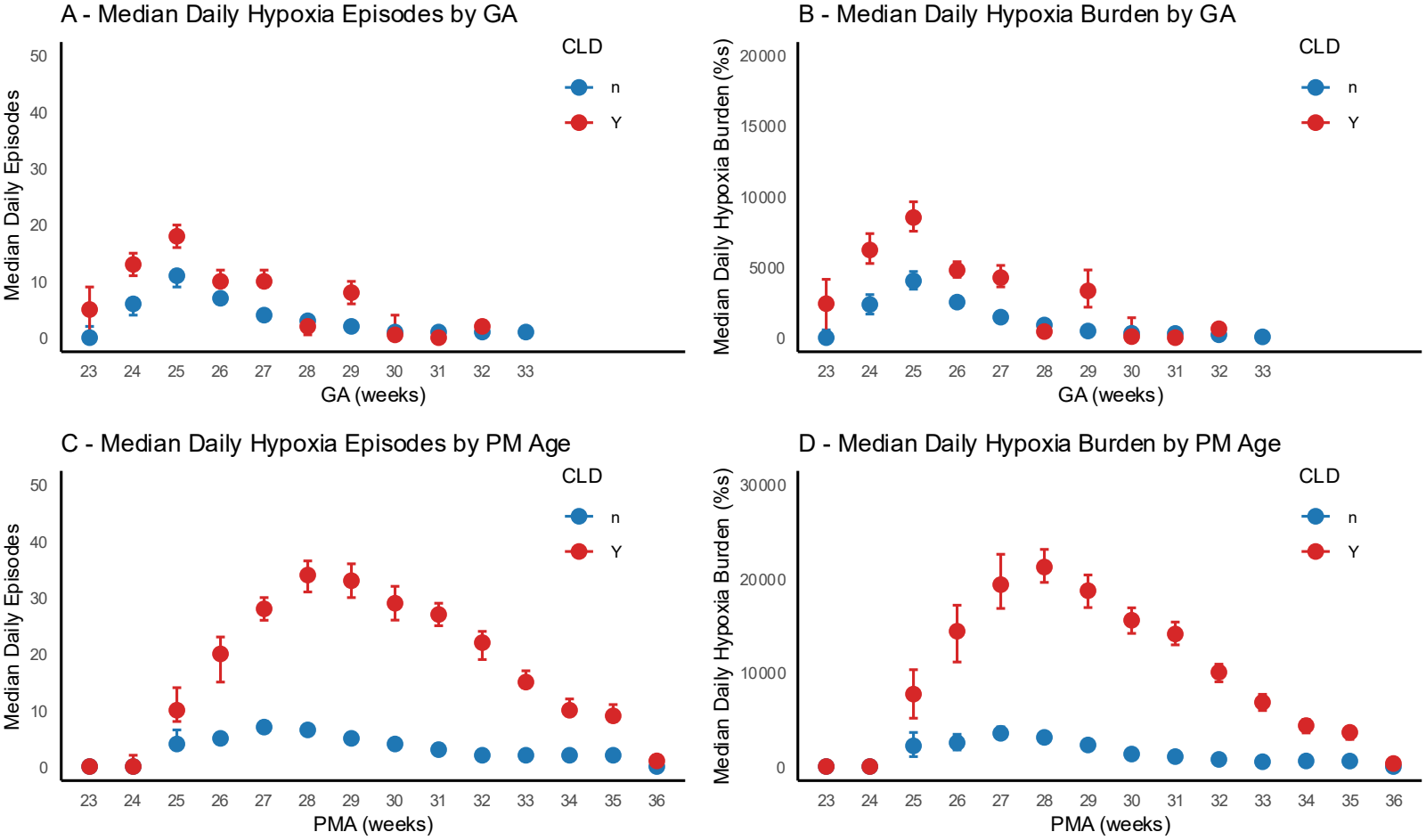
Hypoxia episodes and hypoxia burden by chronic lung disease (CLD) status. Median daily episodes (A) and median daily hypoxia burden (%s) (B) by gestational age (GA) at birth; median daily episodes (C) and median daily hypoxia burden (%s) (D) by postmenstrual age (PMA). Infants without CLD (n) are shown in blue and those with CLD (Y) in red. Points are medians and error bars are bootstrap 95% confidence intervals; where no bar is visible, the interval is narrower than the symbol.

In a sensitivity analysis adding invasive ventilation (square root of days) to the baseline model, the associations between hypoxia exposure and CLD were essentially unchanged. For median daily episodes, the odds ratio per additional episode per day was 1.051 (95% CI 1.034 to 1.069), compared with 1.047 (1.030 to 1.064) without ventilation, and ΔC was 0.007 (0.003 to 0.013), compared with 0.007 (0.003 to 0.014). For median daily hypoxia burden, the odds ratio per additional 1,000 %s per day was 1.081 (1.051 to 1.113), compared with 1.077 (1.048 to 1.107), and ΔC was 0.007 (0.002 to 0.013), compared with 0.008 (0.003 to 0.015). These findings indicate that the associations were not explained by duration of invasive ventilation.

The predictive value of daily hypoxia episodes for CLD was examined with a varying threshold. The optimum threshold, defined as the value maximising the Youden index (sensitivity + specificity − 1), was 9.25 episodes per day (AUC 0.69, sensitivity 0.51, specificity 0.91) (Figure 5).

**Figure 5.**
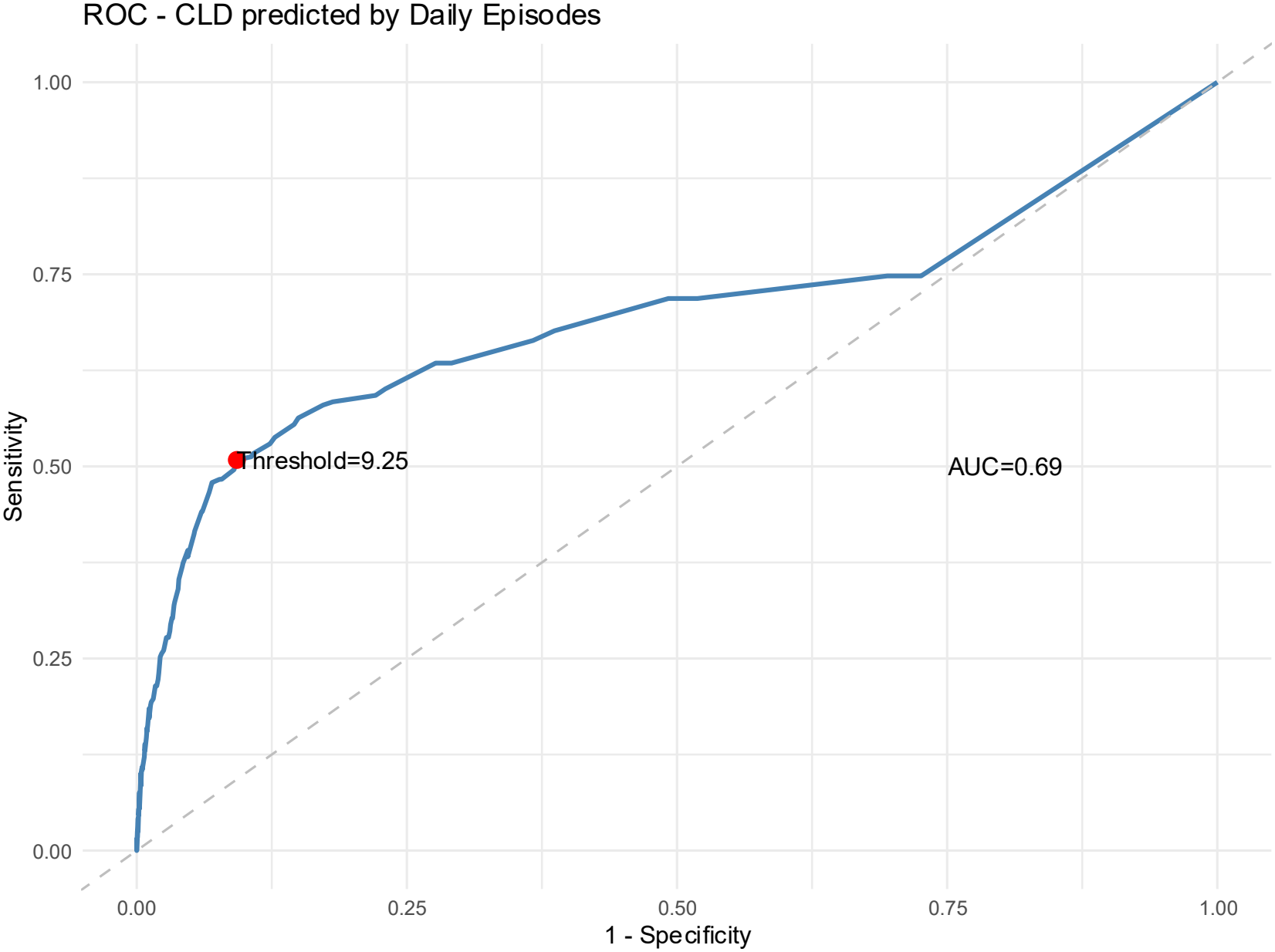
Receiver operating characteristic (ROC) curve for median daily hypoxia episodes as a predictor of chronic lung disease (CLD). The solid line shows the unadjusted performance of median daily episodes across all thresholds (area under the curve [AUC] 0.69). The red point marks the optimal threshold of 9.25 episodes per day, defined as the value maximising the Youden index (sensitivity + specificity − 1). The dashed diagonal line indicates no discrimination (AUC 0.5).

## Discussion

IH occurs frequently in preterm infants with numerous episodes per day. These findings are consistent with previously reported episode frequency patterns [28] and were observed here in a larger cohort. There is a discernible pattern of increasing frequency with increasing postmenstrual age until 27-28 weeks, after which there is a progressive decline.

Previous studies have had varying definitions of IH regarding desaturation threshold and duration and have largely focused on the frequency of episodes as an exposure measure. This study extends this work by examining hypoxia burden as a composite, integrated measure that includes desaturation depth and episode duration by calculating the area between the 80% threshold and the saturation curve.

Predicted risk of IVH, NEC and ROP followed a J-shaped pattern across deciles of median daily hypoxia burden (Table 2). Risk was lowest in decile 5 (ROP 1.61%, NEC 2.35%, IVH 1.25%) and highest in decile 10 (14.42%, 5.89% and 3.90%, respectively). It was also higher in deciles 1–3, where median burden was zero (ROP 4.03–4.48%, NEC 3.35–4.08%, IVH 2.94–3.21%), than in decile 5. Compared with this zero-burden group, risk in decile 10 was more than three times as high for ROP, but only modestly higher for NEC and little different for IVH. The higher risk in the upper deciles did not translate into added predictive value: adding burden to a baseline model of established risk factors did not improve discrimination for IVH, NEC or ROP (ΔC −0.013 to −0.001; all 95% CIs spanning zero; Table 3).

There are several possible explanations for this. First, these outcomes are uncommon (45 IVH, 63 NEC and 83 ROP events among 1,803 infants), so despite a large cohort with many episodes, it is difficult to demonstrate an association. In addition, the baseline models already discriminated well (C 0.78 to 0.92), leaving little room for improvement. Second, the episode definition (SpO_2_ <80% for >10 seconds) may have been too inclusive, diluting any association between more severe episodes and the outcomes. This was one reason an integrated measure was used, which gives greater weight to more severe episodes. However, burden did not improve discrimination over episode count (Table 3), and the two exposures gave almost identical decile profiles, so weighting by depth and duration did not reveal associations that frequency alone missed. Third, IH may be of little consequence for most infants. The finding that IH is common in maturing preterm infants, yet of limited prognostic value for most, is of some importance. However, its apparent ubiquity may partly reflect how it is now measured. High-fidelity physiological recording makes it possible to capture large numbers of episodes, even at a threshold of SpO_2_ <80% for >10 seconds, that would previously have gone unrecorded. Many of these may be physiologically inconsequential, and their inclusion could obscure the association between rarer, more severe exposures and adverse outcomes, consistent with outcome rates rising only in the upper deciles.

A consistent feature across a number of studies is the association between IH and the development of chronic lung disease [16, 20]. Because of the nature of this study, it is not possible to infer a causal relationship between IH and CLD; however, those infants with more impaired respiratory function who go on to develop chronic lung disease may manifest increased IH in the early weeks following birth.

The strength of this study is the large available dataset with 1,803 infants included, accompanied by high-fidelity oxygen saturation measurements for over 970,000 hours. The main limitations are that this was a retrospective, observational study at a single site. Apart from CLD, the short-term outcomes were uncommon, which limited the power to detect associations. With only 52 deaths, half of them within the first 2 weeks of life, the mortality analysis had limited power, and exposure in infants who died was summarised over a shorter, earlier period than in survivors. Other limitations are changes in clinical practice over the decade, the change in CLD definition and death before 36 weeks as a competing outcome. A further limitation is that hypoxia exposure was measured from birth until 36 weeks PMA rather than being aligned to the timing of each outcome, so we cannot establish that exposure preceded the onset of IVH, NEC, ROP or CLD. Baseline C-statistics of 0.78 to 0.92 for the models suggest the baseline covariates (GA, BW) are very strong predictors, so there is little room for improvement.

## Conclusion

This study describes the frequency and daily burden of intermittent hypoxia in the preterm infant and confirms previously described patterns of episodes increasing with postmenstrual age up to 27-28 weeks and then declining. IH is prevalent in preterm infants but, except for the upper deciles of episode frequency and burden, it was not consistently associated with IVH, NEC or ROP. This may be because the selected outcomes have low prevalence, so associations emerge only in infants with the greatest exposure. After adjustment, hypoxia exposure showed no statistically significant independent association with in-hospital mortality. The addition of other physiological measures, such as heart rate variability, to the models may improve prediction and should be the subject of future work.

The association of intermittent hypoxia with the development of chronic lung disease was supported. While causality is not established, further trials examining the efficacy of interventions in reducing IH, and their effect on outcomes, are indicated.

## Data Availability

De-identified data may be available on reasonable request to the corresponding author contingent on approval from the Sydney Children’s Hospital Network Human Ethics Committee.

## Statements

### Author contributions

Robert Halliday: Conceptualisation, methodology, software development, data extraction, writing of the original draft, review and editing and final approval.

Murray Hinder: Conceptualisation, methodology, review, editing and final approval. Sabrina Schaly: Analysis, writing, review, editing and final approval.

Alistair McEwan: Conceptualisation, writing, review, editing, supervision and final approval.

Mark Tracy: Conceptualisation, writing, review, editing, project administration, supervision and final approval.

### Ethics approval and consent

The study was approved by the Sydney Children’s Hospitals Network Human Research Ethics Committee (2021/ETH00824). As the dataset was de-identified, individual patient consent was waived.

### Data availability

De-identified data may be available on reasonable request to the corresponding author contingent on approval from the Sydney Children’s Hospital Network Human Ethics Committee,

## Acknowledgements

We acknowledge funding support from a PhD Australian Government Research Training Program (RTP) Scholarship awarded to Robert Halliday. The funders had no role in study design, data collection, data analysis, data interpretation, or writing of the manuscript.

